# Changing spatiotemporal patterns in 20 years of Japanese encephalitis in Sabah, Malaysian Borneo

**DOI:** 10.64898/2026.12.04.26369686

**Authors:** Cosmo Le Breton, Abdul Marsudi Manah, Jecelyn Leaslie John, Chelsea Baker, Kimberly Fornace, Kamruddin Ahmed

## Abstract

Japanese Encephalitis Virus (JEV) is a vector-borne flavivirus that causes severe viral encephalitis across South-east Asia. Despite co-circulation of all five genotypes in Malaysia, uncertainty surrounding human seroprevalence and its spatiotemporal association with epidemiological risk factors provides significant knowledge gaps. In Sabah, Malaysian Borneo, transmission cycles are poorly understood as long-term spatiotemporal patterns have not yet been formally evaluated. Here we complete the second known retrospective observational study of confirmed JEV cases from Sabah, Borneo using novel population surveillance data from 2019 - 2025 (n = 34), as part of a broader dataset of cases from 2005 onwards (Σn = 71), to complete the first evaluation of spatiotemporal patterns and ecological risk factors of cases using a Bayesian point-process model. We observe a significant increase in JE intensity across the 20-year total study period, represented by a 12.9% annual increase in intensity, accompanied by a geographical expansion in transmission with significant elevation in risk inland, associated with freshwater habitats, with intensity decreasing by 32.0% for every kilometre in distance from freshwater (β =-0.386 km^-1^, 95% CrI: -0.634, -0.158). Whilst cases remain predominantly paediatric (70.4 % age < 15 years; n = 50) with elevated risk in children aged between 5 - 9 years (♂ RR = 6.87, 95% CI: 2.86, 16.5; ♀ RR = 8.91, 95% CI: 4.00 - 19.8), the paediatric skew has reduced since 2019 (61.8%, n = 21). These findings suggest clear spatial patterns of JEV risk and associations with demographic and ecological factors, but further studies are needed to understand drivers of JEV transmission in Sabah, Borneo.

## INTRODUCTION

Japanese Encephalitis Virus (JEV) is a member of the *Orthoflavivirus* genus and is responsible for the majority of viral encephalitis burden in South-east Asia [1]. Globally, JEV is estimated to cause around 100,000 - 200,000 infections in humans annually, and up to 25,000 deaths [2]. Initially leading to mild febrile illness in humans, less than 1% of JEV infections lead to symptomatic Japanese encephalitis (JE) which itself displays a 25 - 30% fatality rate [3]. Neurological complications in survivors of JE are common, and may affect 30 - 50% of survivors which results in long-term cognitive impairment and significant economic losses [4, 5]. A number of vaccines against JEV have been developed, with first-generation vaccines focusing on inactivated designs, before being replaced by the current live attenuated design (SA-14-14-2)[6] which is recommended by the WHO [7] and has been widely deployed across South-east Asia.

JEV is a zoonotic arbovirus **(Figure 1)**, primarily spread by mosquitoes in the *Culex spp.* genus, in natural enzootic transmission cycles maintained in Ardeid (herons and egrets) bird communities, although up to 90 wild and domesticated bird species show seroconversion and viraemia to JEV [8, 9]. High seroprevalence to JEV has been observed in many mammal species (e.g humans, cattle, horses and rodents), however pigs are the only species considered important for the transmission cycle. Importantly, pigs are known amplifying hosts of JEV in domestic epidemic areas, and present high seroconversion rates and high viraemia capable of infecting biting *Culex spp* [10], which can result in complete seroconversion rates in commercial piggeries and subsequent transmission to humans [11]. Moreover, non-vectored direct transmission in pigs has recently been observed through the respiratory route due to the trophism of JEV in the respiratory tract [12]. Other mammals are considered dead-end hosts of JEV infection due to their inability to develop sufficient viraemia for ongoing transmission to blood-feeding mosquitoes [13]. Mitigation measures such as pig vaccination or relocation have been implemented in some countries but have high economic costs [14, 15], and are of limited efficacy in endemic regions with alternative host reservoirs [16].

**Figure 1:**
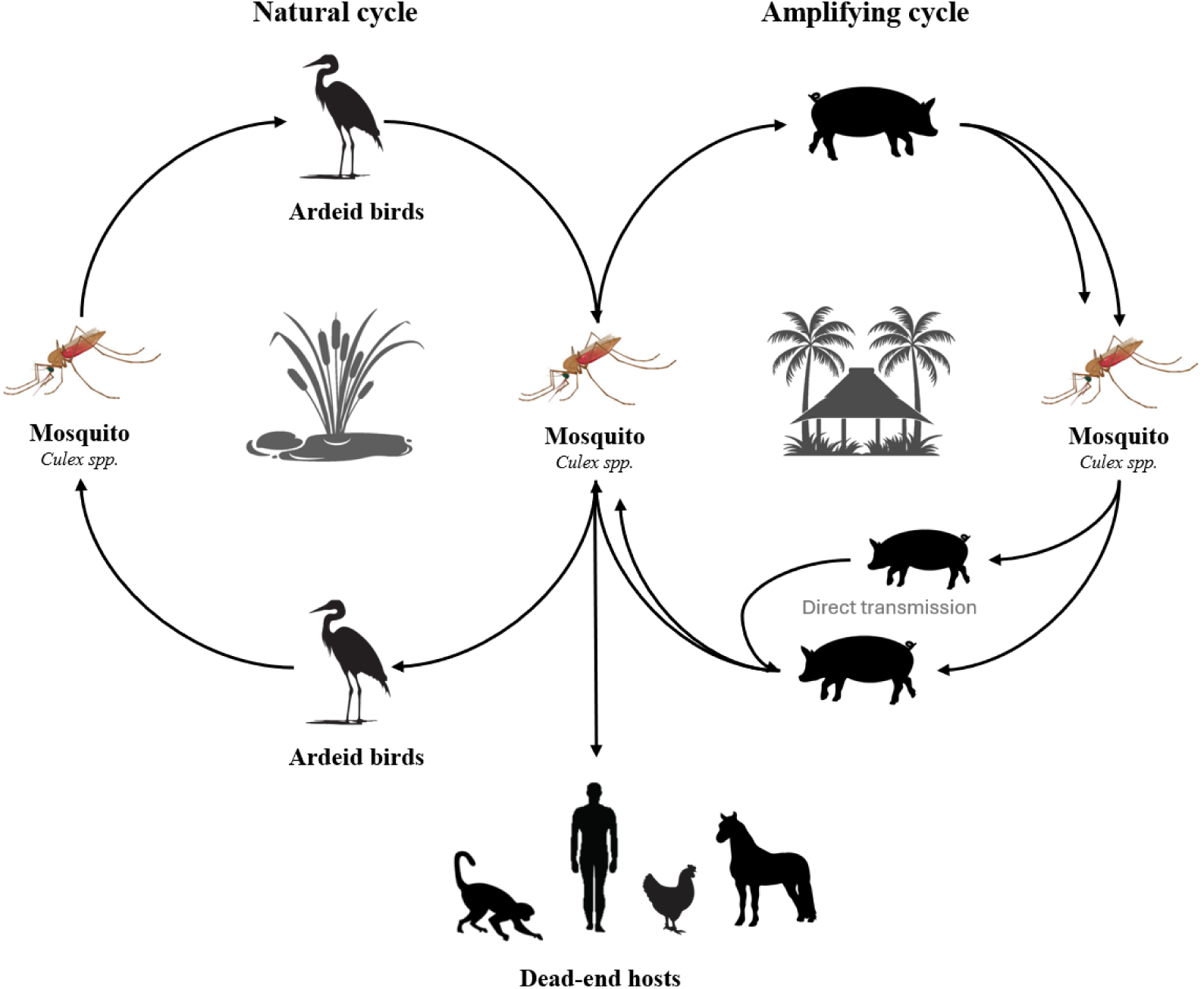
Generalised transmission cycle of Japanese Encephalitis Virus (JEV). Zoophagous mosquito vectors maintain sylvatic enzootic transmission cycles between Ardeid wading birds in wetland habitats (L), generalist vectors transmit the virus across prey categories (C) which facilitates transmission of JEV in amplifying cycles in swine populations including by direct transmission (R), that may result in transmission to dead-end hosts in rural areas.

In areas of high density of dead-end hosts and the absence of wading birds or amplifying hosts, such as urban settings, JEV transmission may be suppressed by anthropophagous vector communities. This may in-part explain the spatial association of JEV endemic areas with rural irrigated rice agroecosystems which have an abundance of both ardeid wading birds and amplifying hosts. The intensification of rice cultivation and piggeries in the last few decades has been associated with JEV invasion and establishment in new areas [17, 18], likely due to increasing availability of breeding habitats for the primary JEV vector, *Culex tritaeniorhynchus* [19]. However, the transmission cycle of JEV remains challenging to characterise in comparison to other arboviral flaviviruses, due to its broad host trophism. Moreover, as an arboviral pathogen, JEV is known to be influenced by changing climatic variables [20, 21] and therefore better understanding the epidemiology of this virus is increasingly important for timely and effective mitigation.

As one of 24 countries in which JEV is endemic, Malaysia displays co-circulating JEV transmission of all five JEV genotypes. As a result, phylogeographical analysis has suggested Malaysia and Indonesia as the ancestral region of all five genotypes [22], in part due to the limited localised transmission of the two genotypes, GIV and GV which are most closely related to JEV’s closest sequenced relative Murray Valley Encephalitis Virus (MVEV). Malaysia is comprised of 13 states and two federal territories, separated by the South China Sea into Peninsular Malaysia in mainland Southeast Asia, and East Malaysia on the island of Borneo. Japanese Encephalitis has been relatively well-documented in Peninsular Malaysia and Sarawak on Malaysian Borneo, with two outbreaks reported in the 1970s and 1980s [23, 24], followed by a number of further seroprevalence studies [15, 25]. Studies from Sabah State, Malaysian Borneo remain scarce, likely because existing reporting systems of clinical cases presenting to healthcare facilities underrepresent true human JEV exposure, although seropositivity has been detected in pigs and other mammals [26, 27]. Additionally, characterisation of transmission cycles of JEV in Malaysian Borneo remains especially poorly known given the unique vector and possible host communities present on the island. A previous retrospective observational study confirmed the presence of low-levels of endemic JEV seroprevalence in Sabah for the period of 2000 to 2018 [28], although live-attenuated vaccines against JEV used elsewhere in Malaysia as part of the National Immunisation Programme are not deployed in Sabah state. Here, we extend this previous work to updated retrospective population surveillance data collected until 2025, explore the epidemiology and spatiotemporal patterns of Japanese encephalitis in Sabah and evaluate ecological risk factors to better inform policy decision-making.

## METHODS

### Study population & inclusion criteria

This is a retrospective longitudinal study using all clinically presenting JE cases, with associated demographic metadata (age, sex, occupation) and georeferenced GPS coordinates, observed in the state of Sabah, Malaysian Borneo between January 2005 and October 2025, notified to the Vector Borne Disease Control Division, Sabah State Health Department (**Figure 2**). The study protocol was approved by the Medical Ethics and Research Committee, Ministry of Health, Malaysia (NMRR ID 25-04140-QCJ). Confirmed cases of JE were defined as according to WHO guidelines [29]. Cases were confirmed at the National Public Health Laboratory in Selangor, Malaysia using anti-JEV IgM detection and/or reverse transcription PCR (RT-PCR) on serum or cerebrospinal fluid samples. For the former, the JE Detect^TM^ IgM Antibody Capture ELISA (InBios International Inc., Seattle, WA) was employed following manufacturer protocol. RT-PCR assays were performed in accordance with established methodologies.

**Figure 2:**
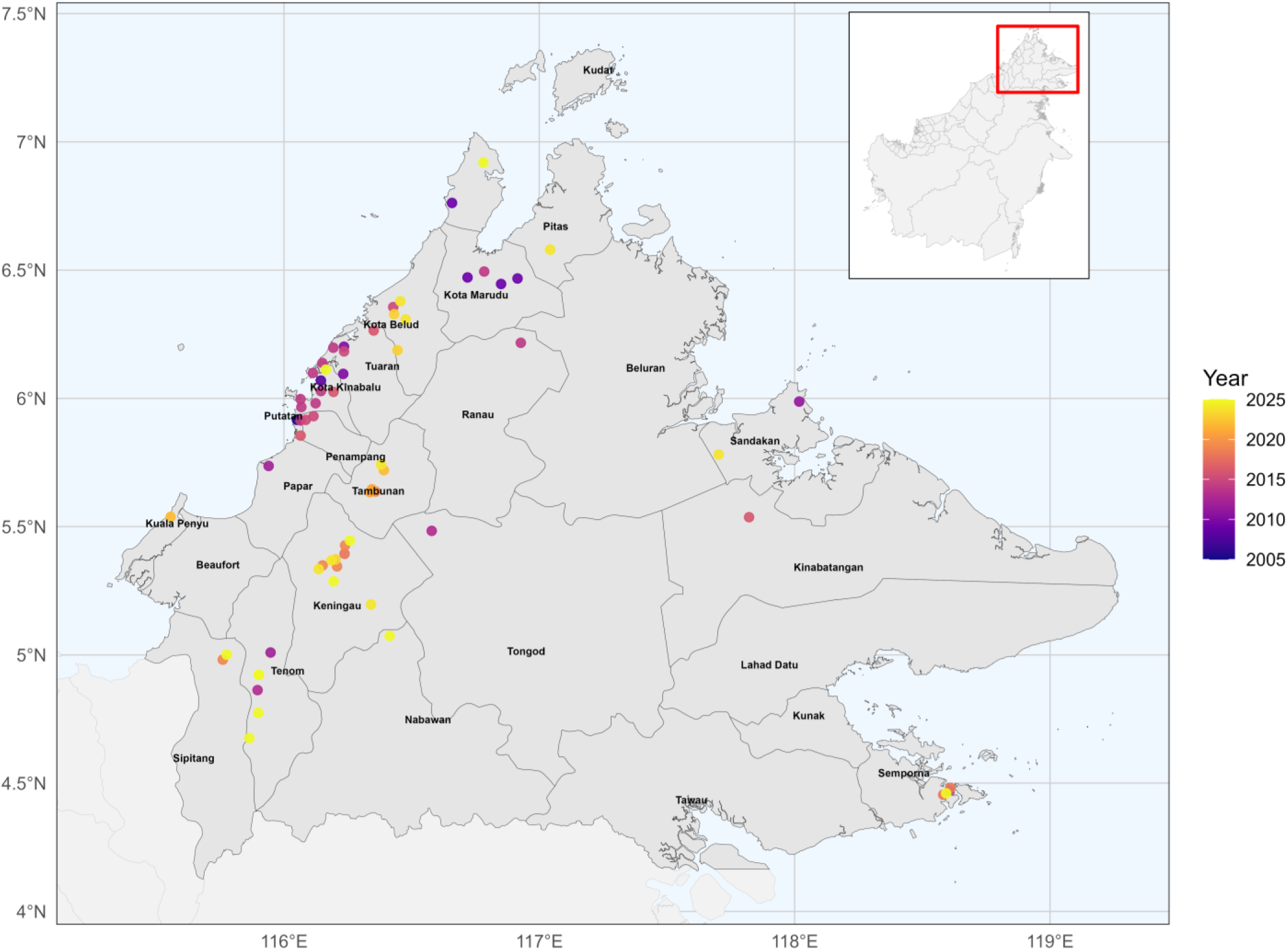
Geolocated confirmed cases of JEV reported from Sabah, 2005 - 2025. Cases coloured by year reported, study area inset.

### Demographic analysis

We obtained population-level demographic data for Sabah state, Malaysia for the period 2005 - 2025 from WorldPop at the 3-arc-second resolution [30, 31]. This was supplemented by detailed district-level age- and sex-structured demographic data for the focal period of 2020 - 2024 and obtained from the Department of Statistics Malaysia (DOSM) [32], to calculate standardised relative risk across demographic strata. Incidence rates during the focal period (2019 - 2025) were calculated as total observed cases at the district-level divided by total population in the concordant year. To evaluate age- and sex-specific relative risk, we employed an indirect standardisation method. To calculate expected cases, statewide incidence was applied to the concordant population category. Observed cases are presented within these same population categories for the year in question. Confidence intervals were derived using the log-transformation method and calculated using the standard error of the natural log of relative risk. Unavailable population denominators for 2019 and 2025 were proxied using 2020 and 2024 data respectively.

### Environmental covariates

We identified plausible ecological covariates, previously identified as associated with JE risk [33]. Euclidean northing, easting, distance to coast and freshwater bodies were calculated from polygons accessed from [OpenStreetMap](https://www.openstreetmap.org/) [34]. Stationary land cover type aligning with the UN-FAO’s LCCS at the 10m resolution was derived from the ESA 2021 v200 model [35], with the proportion of each of forest, aquatic and urban pixels within a 1km radius calculated and included as a continuous stationary land-cover type better able to capture local habitat heterogeneity across Sabah. Annual forest loss at the 1-arc second resolution was quantified using the Hansen Global Forest Change dataset available for the period 2000 - 2024 [36]. To assess JE association with non-stationary livestock proximity, density of swine and chickens at the 10km resolution were accessed from the Gridded Livestock of the World database [37]. All ecological covariates were centred to available integration space in Sabah before inclusion in the model framework. A summary of the environmental covariates is presented in **Figure S1.**

### LGCP Models

We used a point process model to characterise the spatiotemporal distribution of reported JE cases in Sabah from 2005 - 2025. Briefly, this models the intensity or expected number of cases occurring at a given location and time. JE cases were modelled as a spatial Poisson point process using a log-Gaussian Cox process, fitted using INLA/SPDE in the “inlabru” package in R [38].

Observed cases were assumed to arise from this point process with intensity λ(s,t). The general model specified the spatial log-intensity surface as:

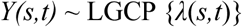

and

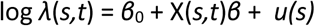

With a fixed intercept β_0_, and temporal, spatial-trend and environmental fixed effects as (X(*s,t*)*β*) and a shared spatial Gaussian random field *u(s)* estimated using the SPDE-INLA approach over a triangulated mesh.

Model development followed a sequential framework (**Figure S2**). Firstly, a shared spatial SPDE field was specified in the baseline model. We then evaluated the fixed spatiotemporal structure by sequentially adding i) a linear effect of year, ii) distance from the coast and its interaction with year, and iii) northing and its interaction with year. The model incorporating year, distance from coast and their interaction was used as the common spatiotemporal structure for evaluating environmental covariates. We added each environmental variable individually to test their associations with JE intensity, following which we tested models with biologically motivated multivariable combinations of environmental variables in the final models employed for prediction. Finally, we evaluated whether allowing the spatial field to vary between approximately five-year periods, with temporal dependence modelled using an AR1 structure improved performance.

Continuous environmental covariates were centred over the available integration space before model fitting. Candidate models were evaluated using structural performance metrics, using deviance information criterion (DIC) and widely applicable information criterion (WAIC), which balance model fit and complexity [39]. Full model specifications and the model-building framework are provided in the Supplementary Methods and **Figure S2**.

All mapping and inferential statistical analysis was completed in R (Version 4.4.1) [40]

## RESULTS

Across the entire period of this study, from 2005 - 2025, a total of 71 JE cases were confirmed from Sabah State. During the focal period of this study, from 2019 through 2025, a total of 34 cases of JE were confirmed (**Figure 2)**. Temporal distribution of cases (**Figure 3**) suggests that across the entire study period (2005 - 2025), mean monthly cases were highest in the months of June (0.619 ± 0.201), and July (0.619 ± 0.212). The highest number of confirmed cases were notified in 2025 (n = 11) and 2014 (n = 10) respectively.

**Figure 3:**
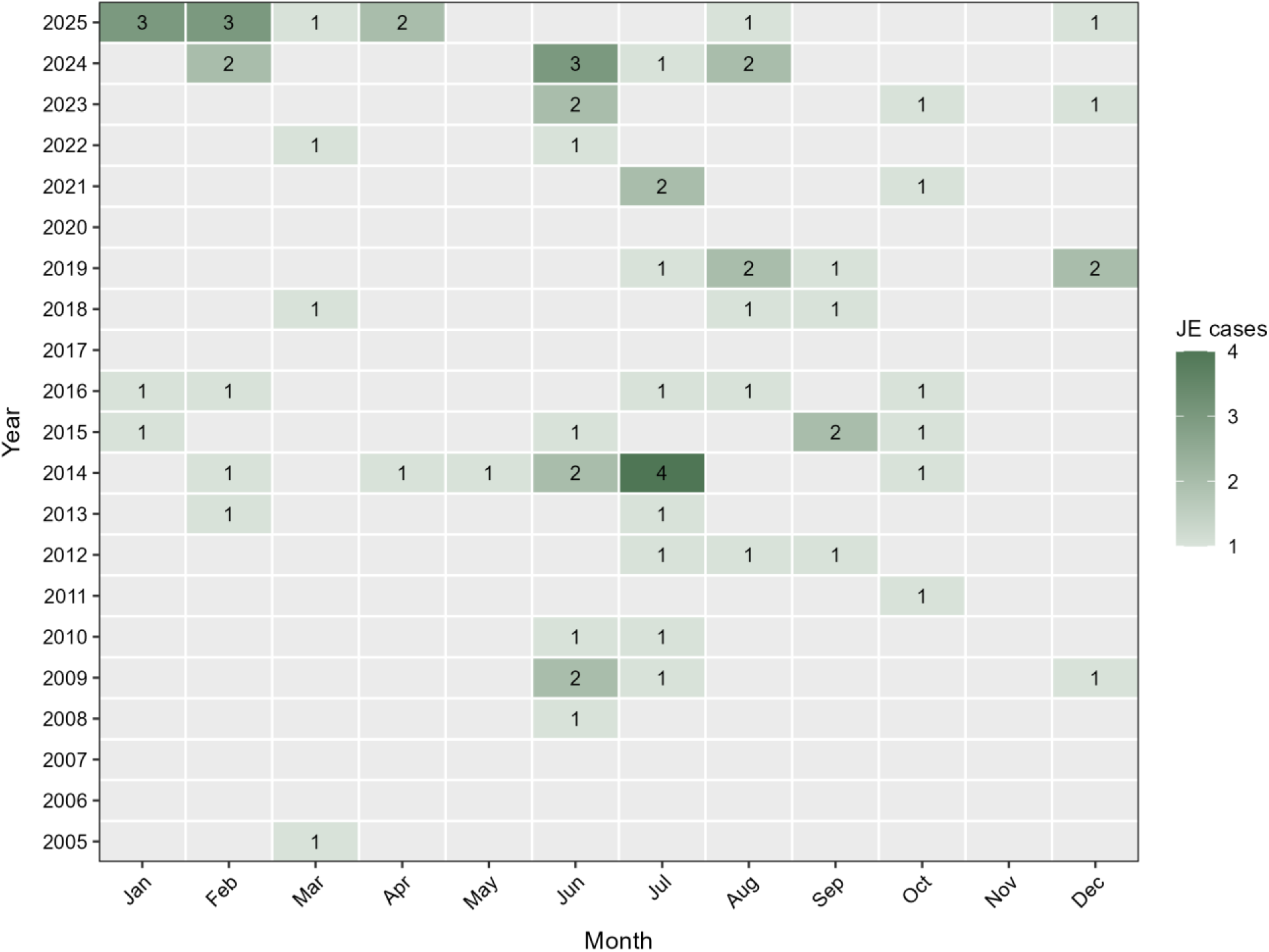
Total cases by month and year across the entire study period (2005 - 2025).

Of the 71 confirmed cases reported since 2005, we found no significant difference in the total cases across months. 50.7% of patients were male (n = 36) and 49.3% were female (n = 35) with mean age of 14.0 years (95% CI: 11.0, 17.3) ranging from 1 to 53 years of age. 70.4% of patients were under 15 years of age (n = 50), as opposed to 61.8% since 2019, of which 47.6% were female (n = 10) and 52.4% were male (n = 11). We also observed age categories with significantly elevated relative risk (**Figure 4).** Relative risk was highest in females between the ages of 5 and 9 (RR = 8.91, 95% CI: 4.00 - 19.8) and males between the ages of 10 and 14 years old (RR = 8.37, 95% CI: 3.76 - 18.6). Two other age groups displayed relative risks significantly greater than expected under the null: males in the 5 to 9 age category (RR = 6.87, 95% CI: 2.86, 16.5), and males in the 50 to 54 age category (RR = 5.89, 95% CI: 1.47, 23.5). Complete relative-risk estimates by demographic group are presented in **Figure S3.**

**Figure 4:**
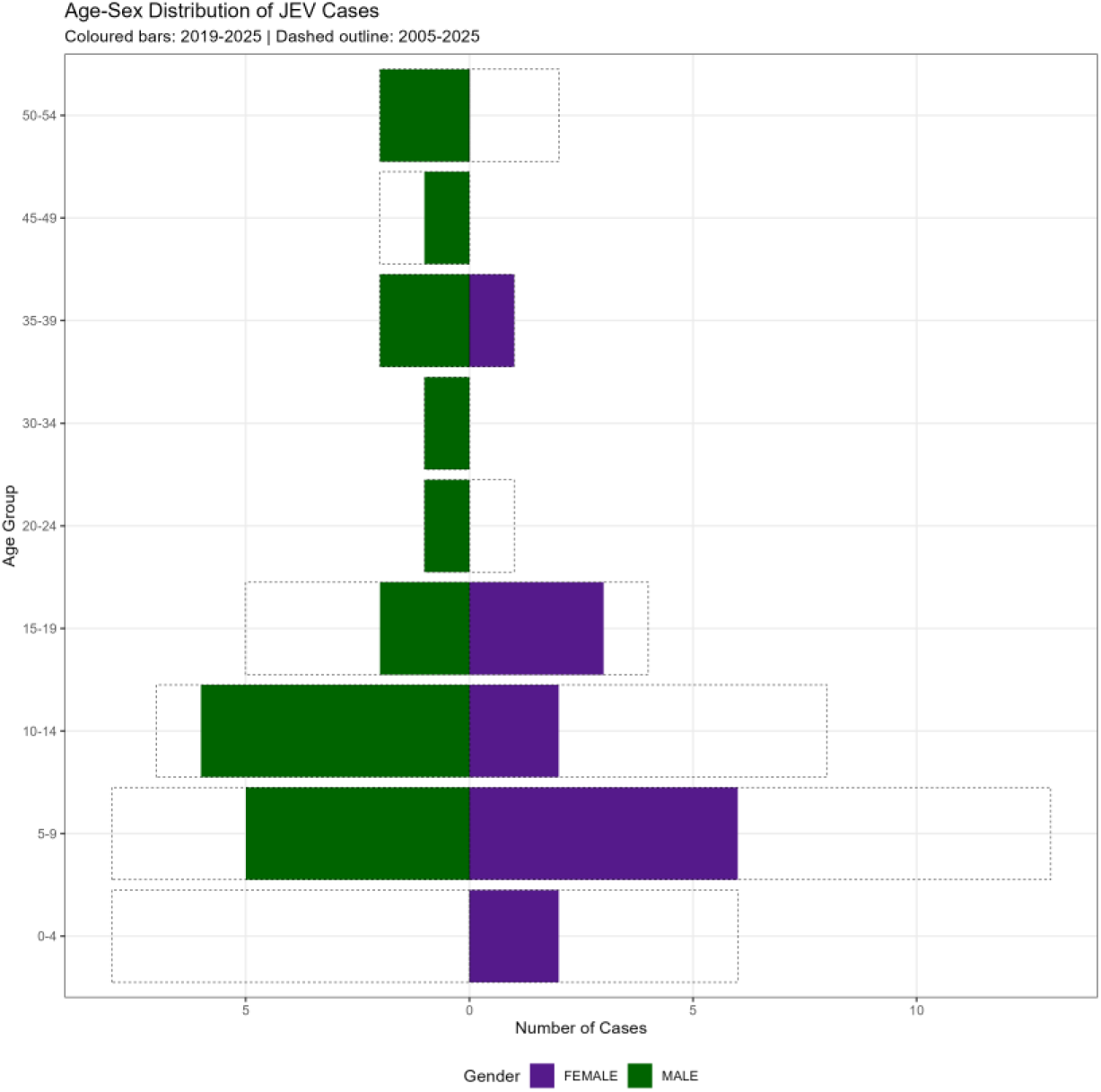
JEV case counts by demographic category for the focal period; males (green) and females (purple). Total cases across the entire dataset (2005-2025) indicated by dashed lines.

Our Bayesian point-process LGCP/INLA model suggested a significant increase in JE intensity across the study period (*β_M2_* = 0.121 yr^-1^, 95% CrI: 0.0680, 0.174), corresponding to a 12.9% increase in intensity per year (*IR* = 1.13, 95% CrI: 1.07, 1.19), and a 11.25-fold increase between 2005 and 2025. The models revealed strong spatial structuring in JE intensity over the study period (**Figure 6),** with the total area of Sabah exceeding the 95^th^ percentile of predicted JE intensity increasing from 1,077 km^2^ in 2005 to 6,123 km^2^ in 2025. The location of estimated population-adjusted maximum JE intensity shifted from coastal Kota Kinabalu in 2005 (**Figure 6A**), to Keningau in 2025, approximately 48km from the coast (**Figure 6B**). The best supported model’s estimate of the posterior fixed interaction effect between year and distance from the coast (**Figure 6C**), corresponded to a 12.2% annual increase in risk per 25 kilometres, and a 9.97-fold increase over the study period for every 25 kilometres inland. Further estimated posterior coefficients of ecological covariates presented in **Figure 6C** from the univariable models, suggest that the only ecological covariate for which the 95% credible interval excludes zero, is the negative association of JE intensity with distance to both lotic and lentic freshwater bodies. This represents an absolute reduction in intensity ratio of 32.0% for every kilometre from freshwater bodies (*IR =* 0.680, 95% CrI: 0.530, 0.854) and elevated risk in close proximity to freshwater habitats.

All additional ecological covariates displayed non-significance, likely due to the small sample size in this study and yielded limited improvements in model performance relative to the baseline spatiotemporal model. Of all covariates tested in successive model fits (**Figure S2**), the best performing multivariate model incorporated both the density of swine and chicken and achieved the lowest WAIC (3,108) and DIC (3,129), although its improvement over the baseline spatiotemporal model was marginal (ΔWAIC = 0.43). Given the collinearity between livestock covariates and the negligible difference in performance, the baseline spatiotemporal model was selected as the most parsimonious. However, it produced only a modest reduction in residual spatial variance over the baseline (ΔSD = -0.11), while the spatial correlation range remained almost unchanged (72.68km_baseline_ versus 72.89km), indicating that JE risk persisted over broad scales even after accounting for ecological covariates.

## DISCUSSION

Our analysis of confirmed JEV cases across the entire period from 2005 through to 2025 suggest both a substantial increase in intensity and a geographical expansion of JE in Sabah. This has been associated with an inland spread of prevalence (**Figure 6, S5**), with locations 25km inland displaying a substantially greater increase in disease intensity through time (**Figure 6**). The highest intensity of JE cases in 2005 was estimated to be clustered in coastal districts of Kota Kinabalu, Tuaran and Penampang in the North-west, whilst in 2025 this had shifted to inland areas of Tambunan, Keningau and Tenom (**Figure 6**). Taken together, these results indicate spatial structuring in JE transmission dynamics in Sabah, with an additional increase in disease intensity and geographical expansion in transmission.

### Land-use change

Alongside this observed spatiotemporal shift in JE case intensity, Sabah has undergone substantial land-use change over the study period, typified by extensive forest loss and conversion, agricultural expansion and intensification, and rapid urbanisation accompanying population growth [41, 42]. In the last 50 years, Malaysian Borneo has lost over 50% of its standing forest cover[41], with large-scale deforestation of lowland forest caused by commercial logging for the expansion and intensification of both industrial and small-holder oil palm, cocoa and rubber plantations [43]. The ecological consequences of habitat loss include loss of functional diversity and habitat connectivity in animal populations [41]. These in turn effect aspects of behavioural, trophic, and dispersal ecology in species involved in the transmission of emerging infectious diseases in Sabah, including the monkey malaria *P. knowlesi* [44], avian influenza [45], and well-documented effects on JEV transmission in other regions [33].

### Freshwater & Forests

Of the seven ecological covariates tested independently, we observed a significant negative association with distance to freshwater bodies (**Figure 6**). In addition, of the ecological covariates tested in multivariate models, forest cover was negatively associated with JE intensity both when assessed individually and after accounting for swine density, although credible intervals overlapped zero. Our findings provide insufficient evidence to establish an independent association between forest cover and JE intensity. Nevertheless, negative associations between JE risk and forest cover have also been reported from China, where forested landscapes were associated with lower JE incidence after accounting for other environmental variables [46]. Forest-cover is therefore more likely to act as an indicator of broader land-use changes including pastoral and arable farming expansion, altered vector habitats, shifting wildlife communities and increased human activity.

### Ecological interpretation

These associations with environmental covariates are likely linked to patterns of JEV transmission cycles. Both rice-paddies and other wetland agroecosystems provide abundant breeding habitats for *Culex* mosquitoes [19], whilst the expansion of agricultural practices alters the overlap between mosquito vectors, wild *Ardeidae* reservoir hosts, domestic amplifying hosts like swine, and humans. In comparison to densely populated, increasingly urbanised coastal districts with increasingly less common animal husbandry, Sabah’s interior contains rice-growing agroecosystems, including wet-paddy cultivation across intermontane plains such as Tambunan [47], and greater numbers of piggeries. This difference in land-use may significantly alter the availability of both vector-breeding sites and competent hosts, and promote enzootics in *Ardeidae* birds and epizootics in amplifying hosts (pigs), resulting in more frequent spillover into humans [17]. The observed inland expansion of JE intensity across the Crocker Range and negative but uncertain associations with forest cover may reflect changes in host distributions due to greater host and domestic amplifying host populations within modified inland landscapes.. The estimated effects for swine density being consistently positive but uncertain across models, provides modest support for the hypothesised importance of swine as amplifying hosts in Sabah. However, the coarse spatial resolution of the livestock dataset and absence of data on smaller-scale husbandry practices and wild suid populations limit inference of their role in observed spatial patterns.

### Vector uncertainty

Nevertheless, mechanistic understanding of vectored transmission underpinning these associations with land-use changes remains poorly developed. Although *Cx. tritaeniorhynchus* is a known primary vector of JEV in other regions of Asia, and is associated with irrigated agricultural habitats, previous efforts to model *Cx. tritaeniorhynchus* environmental suitability across South-east Asia concluded that the island of Borneo displays very low environmental suitability in comparison to mainland Asia [48].

This suggests further research is needed to determine whether *Cx. tritaeniorhynchus* is the primary vector of JEV in insular South-east Asia, or whether other *Culex sp.,* are responsible for JEV transmission. Long-term climate change may also alter JEV transmission through effects on mosquito development, survival rates, competence and on viral incubation periods [49, 50]. Increasing temperatures have also been linked to shifting weather patterns and JEV vectors are known to invade non-endemic regions by long distance wind-borne dispersal [51], a process likely to be affected by climate change.

### Demographic patterns

These underlying changes in spatiotemporal patterns of JEV transmission cycles may have an effect on the shifting demographic structure of JEV infection (**Figures 4 & 5**). For example, invasion of non-endemic regions is associated with less skewed demographic relative-risk and increased incidence in adults due to a lack of natural immunity in susceptible populations [52]. Whilst our data indicate that JEV in Sabah remains a paediatric disease, over time the proportion of paediatric cases is decreasing, alongside a shift in centre of incidence and intensity to inland districts like Tambunan and Keningau. Taken together, this may suggest that JEV is indeed invading areas with high populations of natural reservoir and amplifying hosts, and thereby also, spilling over into human populations with low natural immunity, reflected in skewed incidence risk across demographic groups. Understanding these shifts in transmission cycles and consequences for at-risk populations in this hyper-endemic context requires extensive further research.

**Figure 5:**
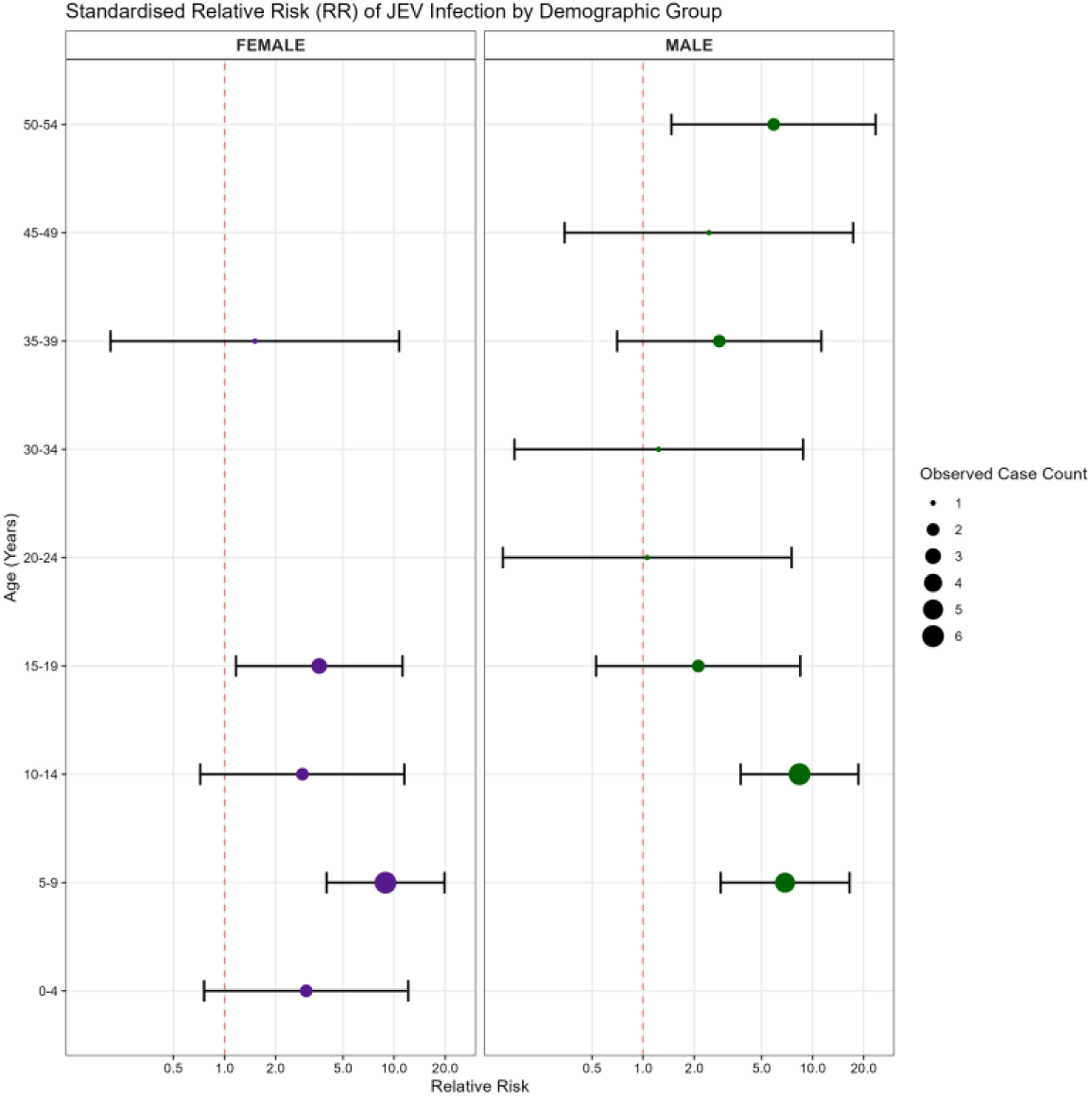
Relative risk values of JEV infection by demographic category for the focal period standardised (red line, RR = 1.0) to statewide incidence at the concordant demographic. Whiskers indicate 95% Cis, derived from SE of log-RR.

**Figure 6:**
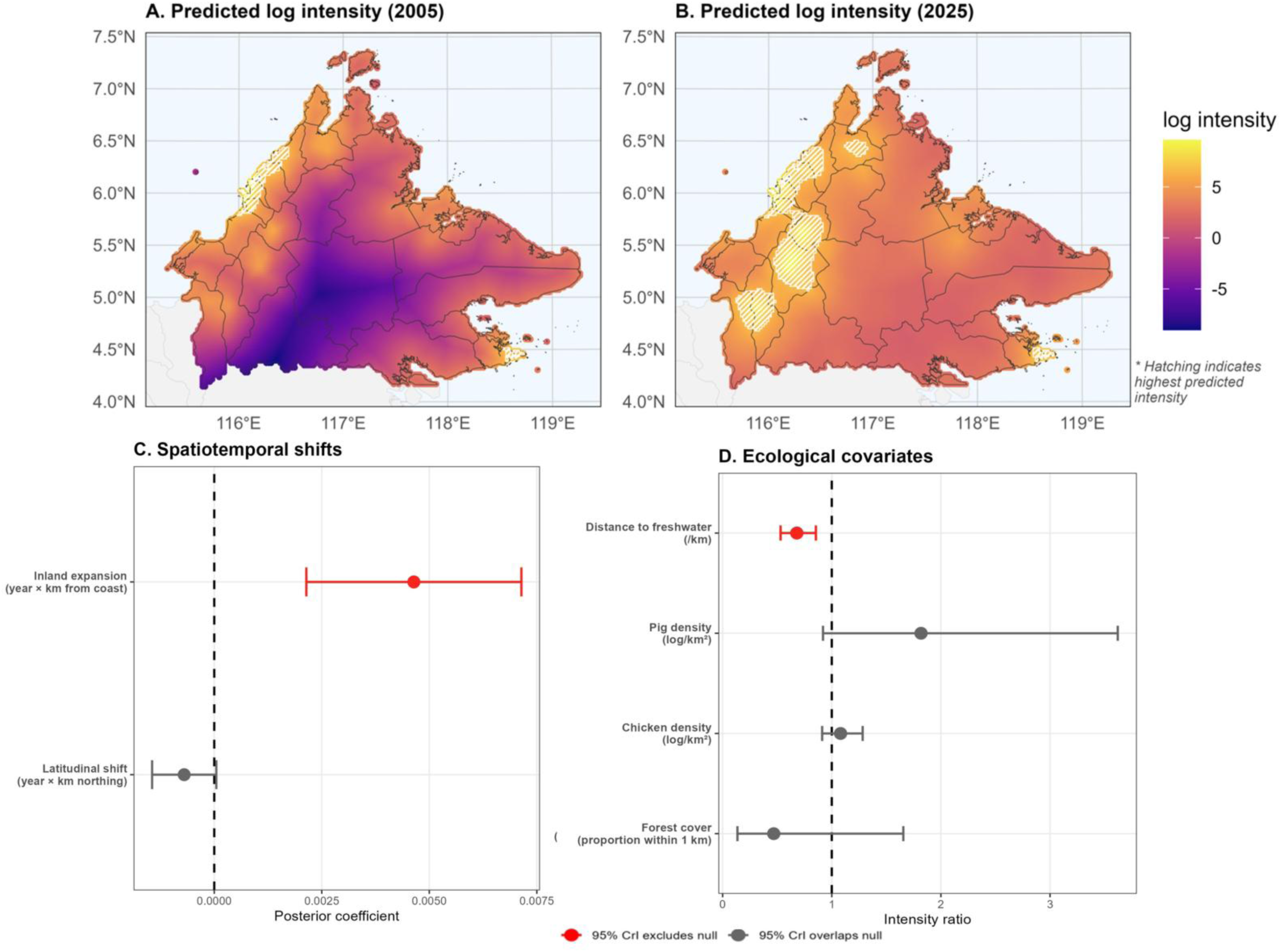
Predicted spatial log-intensity and overlap of JE cases from point-process Bayesian models predicted across Sabah, Borneo during the study period (2005 - 2025). (A) Posterior mean predicted log-intensity surface for 2005 and (B) 2025 obtained from the fitted log-Gaussian Cox process (LGCP). Predictions were generated from the fixed effects and latent spatial Gaussian field using the SPDE-INLA framework. White hatching indicates grid cells with predicted intensity over the 95th percentile of values. (C) Posterior mean coefficients and 95% credible intervals (whiskers) for spatiotemporal terms describing shifts in JE intensity over time on the linear predictor scale. Positive values indicate increasing inland spread whilst negative indicate southward expansion. (D) Exponentiated posterior mean coefficients and 95% credible intervals for ecological covariate terms from stable models. Values >1 indicate positive association with JE intensity, those <1 indicate a negative association. Effects in red indicate those non-overlapping with the null.

### Limitations

These analyses characterise the distribution of reported, laboratory-confirmed JE cases presented to healthcare infrastructure in Sabah, likely poorly capturing the true underlying JEV burden. Spatial and temporal variation in healthcare access, clinical presentation, and diagnostic capabilities may therefore contribute to the observed patterns. Cross-sectional serological surveys in areas of the highest reported JE risk may be able to distinguish patterns in infection from clinical case detections. Whilst our limited data show increasing JE case intensity and inland expansion alongside an association with freshwater and degraded habitats, robust statistical inference was not possible due to this scarcity of confirmed clinical cases of JE across Sabah. This constrained the performance of models fitted with further known JE ecological risk factors [33] and therefore hinders a mechanistic understanding of these patterns. To address this gap, detailed characterisation of the transmission cycles of JEV in Sabah are essential. Understanding the relative importance of both competent hosts and vectors will require substantial investment in integrated surveillance systems that combine entomological sampling, animal host surveillance and epidemiological data collection. An urgent priority is identifying the primary mosquito vector(s) responsible for JEV transmission in Malaysian Borneo, which could directly inform the design of effective vector-control strategies.

Spatiotemporal statistical models building on the framework presented here, would then be better placed to evaluate the environmental drivers of JEV incidence, incorporating these and further climatic, ecological and demographic variables, and their contribution to habitat suitability of the primary vectors. Incorporating ecological data such as proximity to *Ardeidae* bird populations and piggery density at higher resolutions, alongside mobility models able to capture swine trading networks, may quantify their importance in facilitating inland spread of JEV. Genomic sequence data from confirmed human and animal cases would further enhance understanding of these spatiotemporal patterns through phylogeographic approaches that could reveal transmission pathways and provide insight into mechanisms of genotype invasion and co-circulation, especially given that JEV genotypes are known to exhibit differences in climate-sensitivity and vector-trophism [53, 54]. Characterising circulating genotypes would also allow effective deployment of the SA-14-14-2 vaccine [55] in at-risk populations, which displays genotype-varying efficacy. Finally, due to the non-specific febrile symptoms presented in subclinical JE cases, it is likely that the disease burden is underreported in the region, and that true JE burden is significantly higher than currently observed.

## CONCLUSION

Here we complete the most extensive spatiotemporal analysis of JEV in Sabah, Borneo to-date, highlighting the ongoing and increasing risk posed by JEV to populations in Sabah, Borneo. This is accompanied by changing demographic and spatial patterns, with overall increasing JE intensity and geographical expansion in the state of Sabah, accompanied by a shift in clinical cases to inland regions associated with freshwater habitats, providing initial direction for One Health intervention approaches. To better understand risk factors associated with these trends, enhanced integrative surveillance frameworks across the suspected transmission cycles of JEV may provide a mechanistic understanding of transmission, which is ultimately essential to inform the effective deployment of vector control strategies and translational medicine assets in at-risk populations.

## Data Availability

All data produced in the present study are available upon reasonable request to the authors

## Acknowledgements

We’d like to thank the director general of the Ministry of Health, Malaysia for the permission to complete this study. We would also like to thank the Sabah State Health Department who facilitated this study, and their role in the diagnosis, treatment and care of these patients.

## BIBLIOGRAPHY

1. Campbell, G.L., et al., Estimated global incidence of Japanese encephalitis: a systematic review. Bulletin of the World Health Organization, 2011. 89(10): p. 766–774.

2. Quan, T.M., et al., Estimates of the global burden of Japanese encephalitis and the impact of vaccination from 2000-2015. Elife, 2020. 9: p. e51027.

3. Simon, L.V., et al., Japanese encephalitis, in StatPearls [Internet]. 2025, StatPearls Publishing.

4. Fischer, M., et al., Japanese encephalitis prevention and control: advances, challenges, and new initiatives. Emerging infections 8, 2008: p. 93–124.

5. Solomon, T., et al., Japanese encephalitis. Journal of Neurology, Neurosurgery & Psychiatry, 2000. 68(4): p. 405–415.

6. Ohrr, H., et al., Effect of single dose of SA 14-14-2 vaccine 1 year after immunisation in Nepalese children with Japanese encephalitis: a case-control study. The Lancet, 2005. 366(9494): p. 1375–1378.

7. mondiale de la Santé, O. and W.H. Organization, Japanese Encephalitis Vaccines: WHO position paper—February 2015= Note de synthèse: position de l’OMS à propos des vaccins contre l’encéphalite japonaise—février 2015. Weekly Epidemiological Record= Relevé épidémiologique hebdomadaire, 2015. 90(09): p. 69–88.

8. Soman, R. et al., Experimental viraemia and transmission of Japanese encephalitis virus by mosquitoes in ardeid birds. 1977.

9. Cleton, N.B., et al., Age-related susceptibility to Japanese encephalitis virus in domestic ducklings and chicks. The American journal of tropical medicine and hygiene, 2014. 90(2): p. 242.

10. Van Den Hurk, A.F., S.A. Ritchie, and J.S. Mackenzie, Ecology and geographical expansion of Japanese encephalitis virus. Annual review of entomology, 2009. 54(1): p. 17–35.

11. Konno, J., Cyclic outbreak of Japanese encephalitis among pigs and humans. Japanese Journal of Tropical Medicine, 1969. 10(2): p. 132–133.

12. Ricklin, M.E., et al., Vector-free transmission and persistence of Japanese encephalitis virus in pigs. Nature communications, 2016. 7(1): p. 10832.

13. Mansfield, K.L., et al., Japanese encephalitis virus infection, diagnosis and control in domestic animals. Veterinary microbiology, 2017. 201: p. 85–92.

14. Uddin Khan, S., et al., Epidemiology, geographical distribution, and economic consequences of swine zoonoses: a narrative review. Emerging microbes & infections, 2013. 2(1): p. 1–11.

15. Wong, S.C., et al., A decade of Japanese encephalitis surveillance in Sarawak, Malaysia: 1997–2006. Tropical Medicine & International Health, 2008. 13(1): p. 52–55.

16. Yap, G., et al., Serological evidence of continued Japanese encephalitis virus transmission in Singapore nearly three decades after end of pig farming. Parasites & vectors, 2019. 12(1): p. 244.

17. Mackenzie, J.S., D.T. Williams, and D.W. Smith, Japanese encephalitis virus: the geographic distribution, incidence, and spread of a virus with a propensity to emerge in new areas. Perspectives in medical virology, 2006. 16: p. 201–268.

18. Tsai, T., Factors in the changing epidemiology of Japanese encephalitis and West Nile fever. Factors in the emergence of arbovirus diseases, 1997: p. 179–189.

19. Keiser, J., et al., Effect of irrigated rice agriculture on Japanese encephalitis, including challenges and opportunities for integrated vector management. Acta tropica, 2005. 95(1): p. 40–57.

20. Borah, J., et al., Association of weather and anthropogenic factors for transmission of Japanese encephalitis in an endemic area of India. EcoHealth, 2013. 10(2): p. 129–136.

21. Gage, K.L., et al., Climate and vectorborne diseases. American journal of preventive medicine, 2008. 35(5): p. 436–450.

22. Solomon, T., et al., Origin and evolution of Japanese encephalitis virus in southeast Asia. Journal of virology, 2003. 77(5): p. 3091–3098.

23. Fang, R., D. Hsu, and T. Lim, Investigation of a suspected outbreak of Japanese encephalitis in Pulau Langkawi. The Malaysian Journal of Pathology, 1980. 3: p. 23–30.

24. Cardosa, M., T. Hooi, and P. Kaur, Japanese encephalitis virus is an important cause of encephalitis among children in Penang. The Southeast Asian Journal of Tropical Medicine and Public Health, 1995. 26(2): p. 272–275.

25. Simpson, D., et al., Arbovirus infections in Sarawak: the role of the domestic pig. Transactions of the Royal Society of Tropical Medicine and Hygiene, 1976. 70(1): p. 66–72.

26. Oda, K., et al., Cross-sectional serosurvey for Japanese encephalitis specific antibody from animal sera in Malaysia 1993. The Southeast Asian Journal of Tropical Medicine and Public Health, 1996. 27(3): p. 463–470.

27. Wolfe, N.D., et al., Sylvatic transmission of arboviruses among Bornean orangutans. The American journal of tropical medicine and hygiene, 2001. 64(5): p. 310–316.

28. Maluda, M.C.M., et al., Nineteen years of Japanese encephalitis surveillance in Sabah, Malaysian borneo. The American journal of tropical medicine and hygiene, 2020. 103(2): p. 864.

29. Organization, W.H., Japanese Encephalitis: Vaccine Preventable Diseases Surveillance Standards. WHO, 2018. 5.

30. School of Geography and Environmental Science, U.o.S.D.o.G.a.G., University of Louisville; Departement de Geographie, Universite de Namur) and Center for International Earth Science Information Network (CIESIN), Columbia University, Global High Resolution Population Denominators Project, WorldPop, Editor. 2018.

31. Bondarenko, M., et al., Constrained estimates of 2015-2030 total number of people per grid square at a resolution of 3 arc (approximately 100m at the equator) R2025A version v1. 2025.

32. Population at district-level, D.o.S. Malaysia, Editor. 2024, OpenDOSM.

33. Walsh, M.G., et al., High-risk landscapes of Japanese encephalitis virus outbreaks in India converge on wetlands, rain-fed agriculture, wild Ardeidae, and domestic pigs and chickens. International Journal of Epidemiology, 2022. 51(5): p. 1408–1418.

34. contributors, O., OpenStreetMap. 2026.

35. Zanaga, D., et al., ESA WorldCover 10 m 2021 v200. 2022.

36. Hansen, M.C., et al., High-resolution global maps of 21st-century forest cover change. science, 2013. 342(6160): p. 850–853.

37. Robinson, T.P., et al., Mapping the global distribution of livestock. PloS one, 2014. 9(5): p. e96084.

38. Bachl, F.E., et al., *inlabru: an R package for Bayesian spatial modelling from ecological survey data*. Methods in Ecology and Evolution, 2019. 10(6): p. 760–766.

39. Spiegelhalter, D.J., et al., Bayesian measures of model complexity and fit. Journal of the royal statistical society: Series b (statistical methodology), 2002. 64(4): p. 583–639.

40. RTeam, R: A language and environment for statistical computing. 2024, R Foundation for Statistical Computing, Vienna, Austria.

41. Ocampo-Peñuela, N., et al., Impacts of four decades of forest loss on vertebrate functional habitat on Borneo. Frontiers in Forests and Global Change, 2020. 3: p. 53.

42. Gaveau, D.L., et al., Rapid conversions and avoided deforestation: examining four decades of industrial plantation expansion in Borneo. Scientific reports, 2016. 6(1): p. 32017.

43. Abood, S.A., et al., Relative contributions of the logging, fiber, oil palm, and mining industries to forest loss in Indonesia. Conservation letters, 2015. 8(1): p. 58–67.

44. Fornace, K.M., et al., Association between Landscape Factors and Spatial Patterns of Plasmodium knowlesi Infections in Sabah, Malaysia. Emerg Infect Dis, 2016. 22(2): p. 201–8.

45. Klim, H., et al., Serological analysis in humans in Malaysian Borneo suggests prior exposure to H5 avian influenza near migratory shorebird habitats. Nature communications, 2024. 15(1): p. 8863.

46. Song, S., et al., Epidemic changes and spatio-temporal analysis of Japanese encephalitis in Shaanxi Province, China, 2005–2018. Frontiers in Public Health, 2020. 8: p. 380.

47. (DOSM), D.o.S.M., *Sabah Statistics Yearbook 2021 (Buku Tahunan Perangkaan Sabah 2021)*, D.o. Agriculture, Editor. 2021, Kota Kinabalu: Department of Statistics Malaysia.

48. Longbottom, J., et al., Mapping the spatial distribution of the Japanese encephalitis vector, Culex tritaeniorhynchus Giles, 1901 (Diptera: Culicidae) within areas of Japanese encephalitis risk. Parasites & vectors, 2017. 10(1): p. 148.

49. Ciota, A.T., et al., The effect of temperature on life history traits of Culex mosquitoes. Journal of medical entomology, 2014. 51(1): p. 55–62.

50. Kramer, L.D., J.L. Hardy, and S.B. Presser, Effect of temperature of extrinsic incubation on the vector competence of Culex tarsalis for western equine encephalomyelitis virus. The American journal of tropical medicine and hygiene, 1983. 32(5): p. 1130–1139.

51. Ritchie, S.A. and W. Rochester, Wind-blown mosquitoes and introduction of Japanese encephalitis into Australia. Emerging Infectious Diseases, 2001. 7(5): p. 900.

52. Hills, S.L., M. Netravathi, and T. Solomon, Japanese encephalitis among adults: a review. The American journal of tropical medicine and hygiene, 2023. 108(5): p. 860.

53. Faizah, A.N., et al., Evaluating the competence of the primary vector, Culex tritaeniorhynchus, and the invasive mosquito species, Aedes japonicus japonicus, in transmitting three Japanese encephalitis virus genotypes. PLOS Neglected Tropical Diseases, 2020. 14(12): p. e0008986.

54. Schuh, A.J., et al., Phylogeography of Japanese encephalitis virus: genotype is associated with climate. PLoS neglected tropical diseases, 2013. 7(8): p. e2411.

55. Tandan, J., et al., Single dose of SA 14-14-2 vaccine provides long-term protection against Japanese encephalitis: a case–control study in Nepalese children 5 years after immunization. Vaccine, 2007. 25(27): p. 5041–5045.

